# Understanding Women’s Experiences of Heat during Pregnancy and Early Motherhood: An Exploratory Photovoice Study in Segamat, Malaysia

**DOI:** 10.64898/2026.12.24.26371219

**Authors:** Marwa Ramadan, Snigdha Misra, Mogana Darshini Ganggayah, Hamimatunnisa Johar

## Abstract

Exposure to high temperatures in pregnancy is associated with preterm birth, low birth weight and stillbirth, yet little is known about how women in humid Southeast Asia experience and manage it during pregnancy and early motherhood. We conducted a photovoice study in Segamat, a semi-rural district in Malaysia. In November 2026, 14 women took 74 photographs of daily life in the heat and wrote captions. Thirteen attended a two-hour workshop and told the stories behind their chosen photographs. They sorted the photographs into categories, gave each category a title, ranked the categories and listed their challenges and wishes. We combined their analysis with thematic analysis of the workshop transcript and captions. Every household had an air conditioner, yet eight of 13 women sometimes limited cooling because of electricity costs. We identified six themes: a cool home is something women build; cooling that is owned but rationed; care work does not pause for heat; heat on the body of mother and child; small, deliberate reliefs; and reaching care in the heat, on the way to and at clinics. The women wanted cooler roofs, solar power and reliable electricity, shaded walkways and priority parking for pregnant women at clinics, and home visits by community nurses extended beyond special cases. Heat kept them from walking and exercising outdoors. Access to cooling eased the heat but did not remove its burden. It transformed heat into an everyday task of managing household spaces, finances, childcare and clinic visits, borne predominantly by mothers. Heat guidance in antenatal and postnatal care, cooler clinics and housing, and affordable energy are practical strategies the women identified. These exploratory findings come from a small group of women in one district and need confirmation in larger, diverse groups.

## Introduction

Pregnant women and newborns are particularly vulnerable to the adverse effects of rising temperatures. Systematic reviews have linked exposure to high temperatures during pregnancy with preterm birth, low birth weight and stillbirth [1,2], and a recent meta-analysis concluded that escalating heat exposure is a major threat to maternal and neonatal health and should be a priority in national climate and health programmes [3]. These reviews establish that heat harms. They say much less about how women experience heat in the course of an ordinary day, how they cope with it, and what limits their choices. Qualitative research is needed to understand these experiences and to design adaptation strategies that fit women’s lives.

The qualitative evidence that addresses those questions comes largely from sub-Saharan Africa [4]. In Kilifi, Kenya, pregnant and postpartum women continued physically demanding chores in extreme heat with little support from family members, which the authors linked to women’s limited autonomy in the household [5]. A later study from the same area described women managing heat through individual and household practices that gave only temporary relief, with responsibility for adaptation falling largely on the women themselves [6]. In Burkina Faso, heat affected women’s ability to work, their family relationships and breastfeeding, and some cultural practices around the newborn made matters worse [7]. Among women farmers in The Gambia, intersecting social and economic factors shaped whether a pregnant woman could change how she worked in the heat [8]. A community intervention in Kilifi suggests that support for pregnant and postpartum women during hot periods is feasible [9]. Two photovoice studies, from an urban township in South Africa and from rural Zimbabwe, have since shown how housing, water, electricity and conditions in health facilities shape what women can do about heat [10,11].

Most of these studies describe settings where outdoor work, household labour and poorly insulated housing dominate women’s exposure. Published qualitative evidence from Asia is scarce, although a qualitative study of heat adaptation among pregnant and lactating women is under way at three sites in India [12]. Much of Southeast Asia, however, reflects a contrasting reality. Heat is characterised by year-round humidity, while the use of fans and air conditioning in homes is becoming increasingly widespread. Whether cooling is affordable and adequate, and for whom, is a separate question from whether it is present, a point captured in the idea of systemic cooling poverty [13]. A PubMed search on 8 December 2026 for photovoice studies indexed with Malaysia returned 19 records, on topics such as malaria prevention, chronic respiratory disease, HIV care and physical activity among adolescents, and none concerned heat, pregnancy or early motherhood. A further search on 11 December 2026 that combined photovoice, heat and pregnancy, the postpartum period or mothers returned two records, both from sub-Saharan Africa [10,11]. To the best of our knowledge, no photovoice study of heat in pregnancy or early motherhood has been reported from Malaysia or elsewhere in Southeast Asia.

Photovoice is suited to this gap. Participants take photographs of their own lives, discuss them in a group and use them to reach decision makers [14]. In health research it has been associated with a better understanding of community needs and assets, particularly when participation is deep [15]. It empowers women to define and articulate their own experiences of heat-related challenges while generating tangible visual evidence that can inform policy discussions and decision-making.

We therefore conducted a photovoice study with pregnant women and mothers of young children in Segamat, Malaysia. We sought to explore women’s everyday experiences of heat and the ways they manage its effects, identify the coping strategies they perceive as most effective, and document the changes they would like to see in services and institutional responses.

## Materials and methods

### Study design

This was a qualitative, participatory study using photovoice [14], reported in line with the COREQ checklist [16] (S1 Checklist). It formed the qualitative component of Living with the Heat, a seed-grant project on heat and maternal and child health in Segamat (Fig 1).

**Fig 1.**
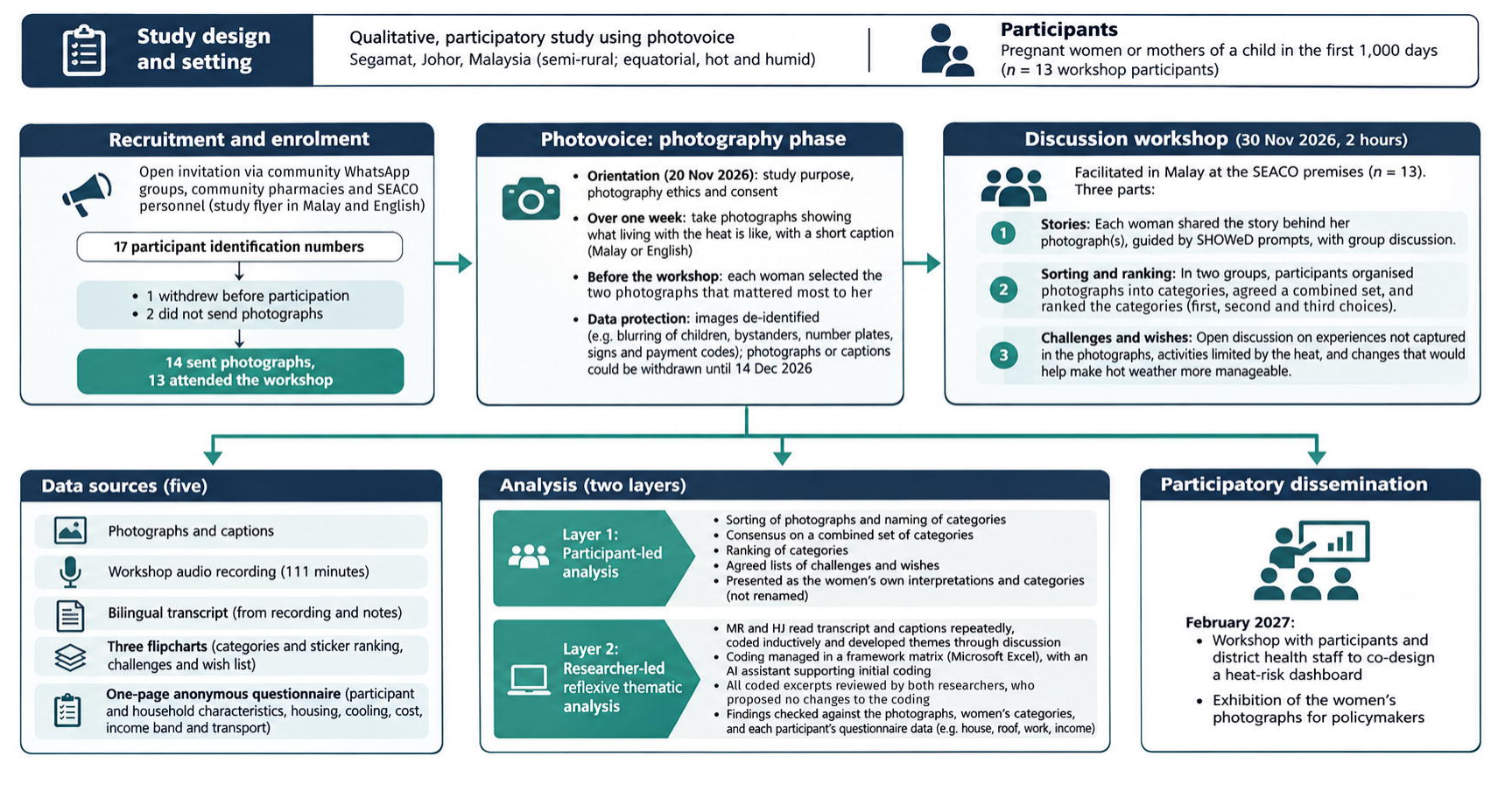
**Participatory photovoice methodology and two-layer analytical framework for exploring maternal and child health experiences of everyday heat in Segamat, Malaysia.**

### Setting

Segamat is a semi-rural district in Johor, Peninsular Malaysia, and the site of the South East Asia Community Observatory (SEACO), a health and demographic surveillance system [17]. The climate is equatorial, hot and humid throughout the year. The photography week fell in late November, at the start of the north-east monsoon, when rain is frequent. The heat described by the women reflects their everyday lived experiences rather than exposure to isolated episodes of extreme heat.

### Participants and recruitment

Women were eligible if they were pregnant or had a child in the first 1,000 days, lived in Segamat and had a phone that could take and send photographs. Recruitment was by open invitation and ran from 12 to 20 November 2026. Administrators of community WhatsApp groups, staff of community pharmacies and SEACO personnel in Segamat were asked to share a study flyer in Bahasa Melayu and English, and interested women contacted the research team directly or registered through a short online form. The surveillance system’s records were not used. Because the invitation was open, the number of women who saw the flyer and did not respond is not known. Seventeen unique participant identification numbers were assigned. One woman withdrew before taking part, two did not send photographs, and 14 sent photographs. Thirteen of the 14 attended the discussion workshop.

Two of the 13 workshop participants, aged 55 to 59, did not report a pregnancy or a child in the first 1,000 days on the questionnaire, and we treat their inclusion as a deviation from the protocol. Both had registered through the open invitation and took part in every activity.

Their photographs and votes formed part of the group sorting and ranking and could not be separated from it, so both were retained in the analysis. When their individual excerpts are set aside, five of the six themes remain supported by at least five women, and the sixth, reaching care in the heat, rests on two women and the group discussion. The study was independent of SEACO’s surveillance activities; SEACO provided the venue.

### Photography phase

Data were collected between 20 and 30 November 2026. After an orientation session on 20 November on the purpose of the study, photography ethics and consent, each woman was asked to take 5 to 10 photographs over one week that showed what living with the heat was like for her, and to send them by WhatsApp to the study phone with a short caption in her own words, in Malay or English. Women were asked not to photograph identifiable people without permission. Before the workshop, each woman was invited to choose the two photographs that mattered most to her.

The team removed messaging-application frames from the images and blurred children, bystanders, vehicle number plates, shop signs and payment codes. Participants could withdraw any photograph or caption until 14 December 2026.

### Discussion workshop

A single two-hour workshop was held on 30 November 2026 at the SEACO premises, in Bahasa Melayu with English summaries for the lead investigator. It was facilitated in Bahasa Melayu by HJ, a native Malay speaker, together with MR, and other team members took notes. Children were welcome and a team member supervised the play area. The workshop had three parts.

1. **Stories.** Each woman’s photographs were projected and she told the story behind the photographs she had chosen. Facilitators used open prompts adapted from the SHOWeD questions (what is happening, why this photograph, how it affects her and her child, why the situation exists, what would help) and invited responses from the group. Two participants spoke first, to show the format, and the remaining women followed in order of study number.
2. **Sorting and ranking.** The participants were split randomly into two groups, each at its own table. Printed photographs were laid out on each table. Each group organised related photographs into categories and gave each category a title. The two groups then compared their categories and agreed on a combined set. Each participant then placed three differently coloured stickers on the categories to indicate her first, second and third choice of what helped most in managing hot weather.
3. **Challenges and wishes.** During an open discussion, participants identified experiences not captured in the photographs, activities they wished to undertake but were unable to because of the heat, and changes that would help make hot weather more manageable. Facilitators documented these responses on flipcharts and presented a summary to the group for review and confirmation.

### Data sources

We drew on five sources: the photographs and captions; the audio recording of the workshop (111 minutes); a bilingual transcript prepared by the study team from the recording and notes; the three flipcharts (categories and sticker ranking, challenges, wish list); and a one-page anonymous questionnaire completed at sign-in. The questionnaire captured participants’ age, pregnancy or postpartum status, educational attainment, employment, household composition, housing and roof characteristics, availability of cooling appliances, cost-related constraints on cooling, household income range and access to transport. Income bands followed the national household income groups from the 2024 Household Income Survey [18].

### Analysis

Analysis had two layers. The first was done by the participants during the workshop: they sorted the photographs, named the categories, reached consensus across the two groups, ranked the categories and agreed to the lists of challenges and wishes. These findings are presented using the women’s own interpretations and categories, which were retained without modification.

The second layer was researcher-led reflexive thematic analysis [19,20] of the transcript and captions. Two researchers (MR and HJ) read the material repeatedly and coded it inductively. The 27 initial codes were grouped into candidate themes, which were reviewed against the coded excerpts, the photographs and the women’s categories, and then defined and named through discussion. Each of the six final themes is supported by excerpts from at least three women and by at least one photograph. Coding was managed in a framework matrix in Microsoft Excel, in which each coded excerpt is linked to the participant, its source in the workshop, a code and a theme (S2 File). An AI assistant supported the initial coding. Both researchers then reviewed every coded excerpt and proposed no changes to the coding. HJ read the Malay original and MR the English translation. We then read each woman’s account alongside her questionnaire, to see how house type, roof, work and income related to what she described.

### Research team and reflexivity

The team brought together maternal and child health epidemiology (MR), implementation research and co-design (HJ), nutrition (SM) and data science (MDG). HJ is a native Malay speaker and MDG also speaks Bahasa Melayu. The lead investigator is a physician-epidemiologist who does not speak Malay and relied on these bilingual colleagues, MDG at the orientation session and HJ at the discussion workshop. One participant was known to two members of the study team before participating.

### Public engagement

Participants shaped the findings directly by choosing what to photograph, selecting which photographs to discuss, and conducting the categorisation and ranking. The findings will be shared in February 2027 through a workshop involving participants and district health staff to co-design a heat-risk dashboard, alongside an exhibition of the women’s photographs aimed at engaging policymakers.

### Ethics

The study was approved by the Monash University Human Research Ethics Committee (project 54592, approved 28 October 2026), including an amendment extending eligibility to the first 1,000 days. All participants were adults aged 18 years or older, and all gave written informed consent, including separate consent items for audio recording and for each use of their photographs. Participants received a token of appreciation of RM50 and a transport allowance for each session attended, with refreshments.

## Results

### Participants

Thirteen women attended the workshop (Table 1). Eleven were aged 30 to 40 and two were aged 55 to 59. One was 31 weeks pregnant, nine had a child aged between 2 and 26 months, and three did not report a status. Most had a diploma (8 of 13). Eight were at home and not in paid work, three were in full-time employment, and two were self-employed. Eleven households reported a gross monthly income below RM5,860, the national threshold for the bottom 40% of households in 2024 [18].

**Table 1.** Characteristics of workshop participants (n=13)

| Characteristic | Women, n (%) |
|---|---|
| **A. The women** |  |
| Age 30 to 34 years | 8 (61.5) |
| Age 35 to 40 years | 3 (23.1) |
| Age 55 to 59 years | 2 (15.4) |
| Pregnant (31 weeks) | 1 (7.7) |
| Youngest child 2 to 12 months | 6 (46.2) |
| Youngest child 24 to 26 months | 3 (23.1) |
| Pregnancy or child status not reported | 3 (23.1) |
| One child | 2 (15.4) |
| Two children | 5 (38.5) |
| Three children | 4 (30.8) |
| Five children | 1 (7.7) |
| Number of children not reported | 1 (7.7) |
| Education: secondary school | 2 (15.4) |
| Education: diploma | 8 (61.5) |
| Education: degree | 3 (23.1) |
| **B. Work** |  |
| At home (not in paid work) | 8 (61.5) |
| Full-time employment | 3 (23.1) |
| Self-employed | 2 (15.4) |
| **C. The household** |  |
| Monthly income below RM2,890 | 3 (23.1) |
| Monthly income RM2,890 to 3,809 | 4 (30.8) |
| Monthly income RM3,810 to 4,839 | 2 (15.4) |
| Monthly income RM4,840 to 5,859 | 2 (15.4) |
| Monthly income RM5,860 to 12,679 | 2 (15.4) |
| Includes an adult over 60 | 5 (38.5) |
| Main transport: car | 12 (92.3) |
| Main transport: motorbike only | 1 (7.7) |
| Characteristic | Women, n (%) |
| **D. The house** |  |
| Brick walls | 12 (92.3) |
| Mixed brick and wood walls | 1 (7.7) |
| Tile roof | 9 (69.2) |
| Zinc roof | 3 (23.1) |
| Asbestos sheet roof | 1 (7.7) |
| **E. Cooling** |  |
| Fan | 12 (92.3) |
| Air conditioner in the bedroom | 12 (92.3) |
| Air conditioner in another room | 6 (46.2) |
| No cooling appliance | 0 |
| Never limits cooling because of electricity cost | 5 (38.5) |
| Sometimes limits cooling because of electricity cost | 8 (61.5) |
| Often limits cooling because of electricity cost | 0 |

Housing was mostly permanent and cooling appliances were universal. Twelve women lived in brick houses, nine under tiled roofs, three under zinc and one under asbestos sheeting.

Every household had an air conditioner, in the bedroom in 12 cases, and 12 had fans. Eight women said they sometimes limit the fan or air conditioner because of the cost of electricity. Five said they never did. Twelve households used a car as their main transport.

### The photographs

Fourteen women contributed 74 photographs, between 3 and 10 each. Few photographs showed people, and those that did were blurred before use. Most showed objects and places: air conditioners, fans and curtained rooms; iced drinks, desserts and meals; roads, trees, gardens and the sea; kitchens and laundry lines; cars and school gates; clinic waiting areas; and items carried for children, such as wipes, a hand-held fan and skin cream. The captions were brief, often humorous, and written in an informal, social media style, for example “All I need is a cool breeze” and “Cooking in this heat is no joke” (Fig 2).

**Fig 2.**
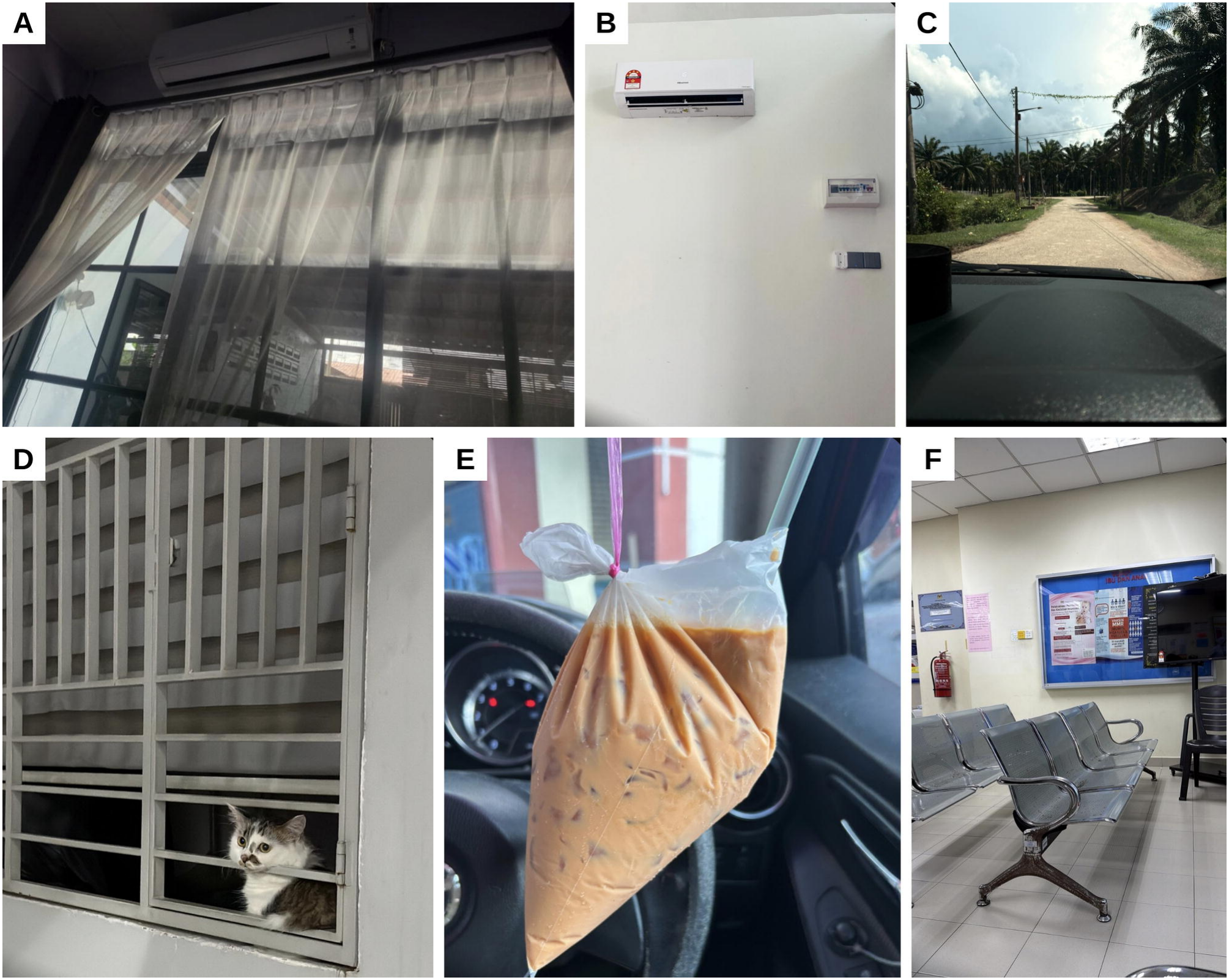
Six photographs taken by participants, with their own captions. (A) “I make sure the room stays dark and cool by tinting the door windows, using blackout curtains, and keeping the air conditioner on.” (010). (B) “The air conditioner is always on, otherwise the baby cannot sleep.” (005, translated from Malay). (C) “Despite being unwell, I still have to send my child to school.” (006). (D) “The hot season makes us uncomfortable. […] Being pregnant, it feels twice as hot.” (004). (E) “my life savior! teh ais ikat tepi [iced milk tea tied in a bag] during this scorching hot day!” (013). (F) “waiting patiently hoping everything goes smoothly” (004).

### Themes from the women’s stories

We identified six themes (Table 2). One observation runs through all of them: every woman in the room had an air conditioner at home, and most of them described deciding, hour by hour, when they could afford to use it. Heat in Segamat was not an event the women waited for. It was a daily condition they managed around children, work and cost. Excerpts are from the team’s translated record of the session and from the women’s own captions, and women are identified by participant identification number.

**Table 2.** Summary of the six themes.

| **Theme** | **What it describes** | **An illustrative photograph** | **In the women's words** | **Participants who raised it** |
|---|---|---|---|---|
| 1. A cool home is something women build | Blocking light, managing rooms and roofs so the house stays bearable | Living room with a tinted sliding door and blackout curtains (010) | "The concept of the house is to block light, so it's cooler." | 002, 006, 008, 010, 012, 014 |
| 2. Cooling that is owned but rationed | Rules for when the air conditioner runs, set by the electricity bill | Air conditioner and fan running together (010) | "Without an inverter, the bill skyrockets." | 002, 004, 006, 007, 008, 009, 010, 013, 014 |
| 3. Care work does not pause for heat | Taking children to school, cooking, childcare and paid work carried on regardless | The view from the driver's seat while taking a child to school when unwell (006) | "I had to do it anyway." | 001, 003, 005, 006, 007, 008, 009, 010, 012, 013, 014 |
| 4. Heat on the body of mother and child | Pregnancy symptoms, sleep, eczema, and a newborn left unswaddled | A cat at the window, indoors (004) | "Being pregnant, it feels twice as hot." | 002, 004, 005, 007, 008, 012, 013 |
| 5. Small, deliberate reliefs | Cold drinks, gardens, trees and views that make a hot day bearable | Iced milk tea (teh ais) tied in a plastic bag (013) | "I feel calm watching them [the plants] grow from small to big, like my children." | 001, 005, 010, 012, 013 |
| 6. Reaching care in the heat | Long waits, distant parking with no covered walkway, frequent clinic visits | The clinic car park (014) | "I waited from 9 am until 1 pm. My pulse went up to 120." | 002, 004, 014 |

### Theme 1. A cool home is something women build

Asked what helps most in hot weather, the women ranked being indoors first. Their photographs show that this refuge is made, not given. One mother described her living room as a system: a tinted sliding door to which her husband added more tint, blackout curtains, and a fixed setting on the air conditioner.

”The concept of the house is to block light, so it’s cooler.” (010)

Others lived with rooms that defeated these efforts. A bedroom that faces the afternoon sun stayed hot “even with two fans on” (006). Another woman photographed a room in the middle of her house, enclosed after an extension:

”My room is in the middle of the house; the window faces another room. The heat gets trapped.” (008)

Roofs were named without prompting. One woman said simply that she was “grateful it’s not a zinc roof” (002). The women understood their houses as the first determinant of how hot a day would feel, and they spoke about walls, windows and roofs with the precision of people who had tested each one.

#### Theme 2. Cooling that is owned but rationed

All 13 households had an air conditioner. Eight women reported that they sometimes limit cooling because of its cost. In the stories, this took the form of rules. One household runs the air conditioner only in the afternoon:

”We always use the fan. At 1 pm we use the air-con. Only in the afternoon.” (002)

Another has a single unit, in the living room, while the bedroom stays hot (006). Two women described the inverter as the technology that made continuous cooling possible at all:

”Without an inverter, the bill skyrockets. We didn’t use an inverter before, and the bill was expensive.” (010)

When participants subsequently developed titles for their photographic categories, the same idea resurfaced succinctly: when it is hot, the bill soars. It shaped their wish list as well, with requests for solar panels, an uninterrupted electricity supply, and a way to dry clothes that does not add to the bill. One mother described stepping into shops to stand near the freezer, to “borrow the A/C” for a moment (013). Access to cooling, in this group, was not the constraint. The cost of running it was the main concern.

#### Theme 3. Care work does not pause for heat

The most consistent feature of the stories was obligation. A mother who was unwell with an infection still drove her eldest child to school at midday, with the car’s air conditioner turned low because she had chills and the vent pointed at the child in the back seat.

”I had to drive in the heat while unwell. I had to do it anyway.” (006)

Heat dictated the daily routines and schedules of the household. One woman cooks at 8.30 am because “by 10 to 11 am it’s already hot” (012). Another locks the front door to keep a toddler who wants to play outside in the house: “Only one child, but chaos” (008). A mother with a newborn and an older child to take to school each morning photographed a bag of iced milk tea and called it a “life savior” (013).

Paid work carried the same logic. A property agent meets clients outdoors whatever the weather (003). A livestock farmer begins hot days by putting on a hat, because “it feels like my brain is boiling” (005). In the open discussion the women added that pregnancy does not change these responsibilities: women work until delivery, because there is no maternity leave before the birth.

#### Theme 4. Heat on the body of mother and child

The participant who was 31 weeks pregnant photographed her cat at a window inside the house, and explained in the workshop that the cat prefers to stay indoors under the air conditioner. Her caption read:

”The hot season makes us uncomfortable. […] Being pregnant, it feels twice as hot.” (004)

A mother recalled working outdoors during an earlier pregnancy with a racing heart, drinking plain water throughout the day “so my heartbeat wouldn’t be too fast” (007). The group’s list of what pregnancy in the heat involves was specific and unsentimental: frequent showers, morning sickness, irritability, back pain, interrupted sleep, and leg cramps when the air conditioner is left on throughout the night.

Skin problems were a recurring subject. Four women described eczema or heat-related itching in themselves or their children. For one baby, the air conditioner is a treatment as much as a comfort: without it “the baby scratches their head and body” (012).

In one account, heat changed a custom.

”This is the new baby. No longer swaddled because it’s hot. Malay culture says babies must be swaddled (bedung). At two months, we stopped swaddling.” (013)

#### Theme 5. Small, deliberate reliefs

This theme gathers photographs of things that gave the women comfort and relief. Food and drink, the largest part of it, was the category they ranked second, after the home itself. Much of the relief came as a drink. Iced milk tea (teh ais) tied in a plastic bag was “for my emotions: stress and tiredness” (013). Iced coffee in the late afternoon, once the child is asleep, was “my me-time” (012). Coconut water was taken without ice, because “with ice, you want more and more” (010).

The rest was greenery. A mother who raised a back garden from seedlings said: “I feel calm watching them grow from small to big, like my children.” (001)

A houseplant was “therapy for the eyes” (005). One woman, who grew up among the trees of a FELDA (Federal Land Development Authority) settlement, photographed the shaded road her child takes home from school and turned the picture into an argument: “we must plant many trees, not cut them down” (010). These images are easy to read as incidental. The women did not treat them that way. They presented them as the means by which a hot day is endured.

#### Theme 6. Reaching care in the heat

Heat followed the women to the health system. The pregnant participant attends clinic almost every week for a high-risk pregnancy.

”I waited from 9 am until 1 pm. My pulse went up to 120.” (004)

A mother photographed the clinic car park: “The parking is far, so you have to walk. There’s no roof or shelter” (014). Another, thinking of the patients she sees at the public hospital, said that if she could build it herself she would put in air conditioning (002). When the participants sorted the photographs, one group placed the clinic among life’s essentials, because a mother often attends until her child is two.

Their requests followed from these accounts: parking reserved for pregnant women, a shaded walkway from the car park to the clinic, and home visits from village nurses beyond the special cases that receive them now.

### The women’s own categories and ranking

The two groups produced overlapping sets of categories and then agreed on a combined set of seven (Table 3). One group had placed hospital and clinic photographs within essentials.

**Table 3.** Categories named by participants, and sticker ranking of what helps most in hot weather.

| Rank | Category, as named by the women | What the photographs showed | First choice, n (%) | Second choice, n (%) | Third choice, n (%) | Total stickers, n (%) | Related theme |
|---|---|---|---|---|---|---|---|
| 1 | Indoor condition and comfort zone | Fans, air conditioners, curtained rooms, breathable clothing for babies | 6 (54.5) | 4 (33.3) | 1 (10.0) | 11 (33.3) | 1 and 2 |
| 2 | Food and beverages | Cold drinks, desserts, coconut water, coffee, satay, Thai and Western meals, fruit | 5 (45.5) | 3 (25.0) | 2 (20.0) | 10 (30.3) | 5 |
| 3 | Essentials | Water dispenser, items for babies, washing the car | 0 | 2 (16.7) | 3 (30.0) | 5 (15.2) | 3 |
| 4 | Hospital and clinic | Air-conditioned clinics, waiting areas | 0 | 2 (16.7) | 1 (10.0) | 3 (9.1) | 6 |
| 5 | Nature and view | Sea, trees, green views | 0 | 1 (8.3) | 1 (10.0) | 2 (6.1) | 5 |
| 6 | Daily | Cooking, laundry, | 0 | 0 | 2 (20.0) | 2 (6.1) | 3 |
| Rank | Category, as named by the women | What the photographs showed | First choice, n (%) | Second choice, n (%) | Third choice, n (%) | Total stickers, n (%) | Related theme |
|  | activities, with entertainment | brisk walks with a child, working outdoors, television |  |  |  |  |  |
| Not ranked | Hobbies | Gardening, taking children to the park | 0 | 0 | 0 | 0 | 5 |

After discussion the participants kept them apart “because the explanation is different”: essentials were things that make daily life with a child easier, such as a water dispenser used to prepare milk, while clinic visits were an obligation that continues “until the child is two years old”. The two groups’ indoor and comfort zone categories were merged. Entertainment was folded into daily activities. The participants distinguished nature and views, which are looked at to calm the mind, from hobbies, which are done when there is time.

In the sticker ranking of what helps most in hot weather, indoor conditions and comfort ranked first, closely followed by food and drink. Essentials came third and hospital or clinic fourth. Hobbies received no stickers.

Sticker counts are from the flipchart photograph. In total, 11 first-choice, 12 second-choice and 10 third-choice stickers were placed, so not every woman used all three. Percentages are of all stickers placed for that choice, and of all 33 stickers for the total.

### Challenges and wishes

Asked what the photographs had not captured, the women first named activities they wanted to do and could not: hiking, brisk walking, Zumba, walking outside and shopping. They then listed bodily and household burdens: frequent showers for pregnant women and babies, eczema that needs constant moisturiser, the symptoms of pregnancy described under Theme 4, working through late pregnancy, and the rising cost of electricity.

Table 4 arranges what the women asked for by who could act on it. Most items come from the wish list, one comes from the challenges list and one from a photograph story. Some were personal, such as a swimming pool that children can use. Most were directed at services and authorities.

**Table 4.** What the women asked for, arranged by who would act.

| **Who takes responsibility?** | **What the women asked for** | **Their reasoning** | **Where was it raised** | **Related theme** |
|---|---|---|---|---|
| **Health services** | Special parking for pregnant women at clinics | Parking is far and the walk is unshaded | Wish list | 6 |
|  | A shaded walkway from the car park to the clinic | The parking is far and there is no roof or shelter on the walk | Photograph story (014) | 6 |
|  | Home visits by community nurses (nurse desa), beyond special cases | Mothers must attend clinic often until the child is two | Wish list | 6 |
| **Who takes responsibility?** | **What the women asked for** | **Their reasoning** | **Where was it raised** | **Related theme** |
| **Housing and local government** | Roof improvement for zinc roofs | Zinc roofs are hot | Wish list | 1 |
|  | Water sprinkler on the roof | Cools the house, and the sound of water is calming | Wish list | 1 |
|  | Light-coloured, reflective paint on roofs and walls | White paint reflects heat | Wish list; may have been prompted by a facilitator | 1 |
| **Energy** | Solar panels and an uninterrupted electricity supply | Bills are high, and cooling fails in a power cut | Wish list | 2 |
|  | Affordable use of a clothes dryer | Unpredictable weather, but dryers raise the bill | Wish list | 2 |
| **Employers** | Protection for women working late in pregnancy | No maternity leave before delivery | Challenges list | 3 |
| **Community** | Access to swimming pools | Not everyone has one | Wish list | 5 |
| **Personal** | Comfortable, breathable clothing | Light, thin cotton is cooler | Wish list | 4 |

The employers row comes from the challenges list: the women raised it as a problem and did not propose a specific measure. The shaded walkway comes from one woman’s photograph story.

## Discussion

### Principal findings

Women in Segamat used photographs to show that living with heat during pregnancy and early motherhood is continuous, mostly domestic work. Every participant had an air conditioner at home, and the group ranked indoor comfort as what helps most. Yet their stories were about rationing that comfort: timing the air conditioner, using curtains to block sunlight, watching the electricity bill, and organising cooling around a baby’s sleep and skin. Six themes describe this work. They run from building a cool home and rationing its cooling, through care work that does not pause and the effects of heat on the bodies of mothers and children, to the small reliefs that make a hot day bearable and the heat met on the way to care. The women also named what heat took from them, including walking and exercising outdoors. Their own proposals were specific and aimed largely at clinics, housing and energy.

### Comparison with other studies

Our findings agree with qualitative studies from Kenya, Burkina Faso and The Gambia on one central point: adapting to heat falls mainly on women themselves, within limits set by household resources and roles [5–8]. A systematic review of qualitative research worldwide found that environmental, cultural and socio-economic factors shaped how pregnant women were exposed to heat and managed it, and that half of the available studies came from African settings [4]. Comparable published accounts from Asia are scarce, and a qualitative study now under way in India should help to fill that gap [12]. In Kilifi, women described individual and household practices that offered temporary relief and added to caregiving demands [6]. The same pattern appears here in a different material form. Instead of carrying on heavy chores outdoors [5], our participants carried on taking children to school, cooking and attending clinics, and added the tasks of running and paying for cooling.

Two recent photovoice studies with pregnant and postpartum women in sub-Saharan Africa are the closest precedents for this work. In an urban township in Tshwane, South Africa, women’s cooling efforts were undermined by heat-trapping housing and limited water and electricity, a state the authors called “un-coping” [10]. In rural Zimbabwe, homes became heat traps, and overheated health facilities without cooling or power made women fear giving birth there [11]. Similarly, our participants were concerned with housing and with heat at health facilities. The difference lies in what limited them. In those settings the means of cooling were absent or unreliable. In Segamat the means were present in every home, and the constraint was the cost of running them. We describe this as rationed cooling.

Three features of our setting differ from that literature. First, mechanical cooling was universal in this group, as it is in much of Malaysia. The International Energy Agency has reported that almost 80% of households in Malaysia and Singapore own an air conditioner, against fewer than 10% in several neighbouring countries [21]. Buying an air conditioner was within reach of these households, most of which were in the lower national income bands.

The difficulty lay in running it. The relevant question was therefore affordability and adequacy, which is the concern of work on systemic cooling poverty [13]. Eight of 13 women sometimes limited cooling because of cost, and the wish list asked for solar power and reliable supply. Second, children were the organising principle. Women explained almost every cooling decision by a child’s sleep, rash or safety, and said little about their own comfort outside pregnancy. Third, cultural practice bent to heat. In Burkina Faso, customs around the newborn were reported to worsen the effects of heat [7]. Here, one mother described stopping swaddling (bedung) at two months because of the heat and her baby’s rash, although swaddling is a customary practice that is also used to settle infants. Both observations suggest that postnatal advice on heat needs to engage with local newborn care practices.

The account of the one pregnant participant is consistent with the epidemiological concern about heat in pregnancy [1–3]. She felt heat “twice as hot”, attended clinic almost every week for a high-risk pregnancy, and reported a pulse of 120 after waiting four hours. We cannot generalise from one woman, but her photograph of the waiting room identifies antenatal care itself as a point of exposure for the women who need it most.

### Implications for policy and practice

The women’s wish list maps onto actions that different sectors could take.

#### Health services

Heat can be addressed within routine antenatal and postnatal care, as others have recommended [6], and a co-designed package of heat adaptation measures for pregnant women is being evaluated in rural Zimbabwe [22]. Our participants pointed to waiting times, shade and parking at clinics, and to home visits by community nurses for women who should not be travelling and waiting in the heat. These are operational changes within the reach of district health offices and fit wider calls to adapt primary health care to a changing climate [23].

#### Housing and local government

Participants singled out zinc roofs as hot. Light, reflective roof paint was also discussed in the workshop, although the idea may have been introduced by a facilitator. The acceptability of cool roofs has been studied elsewhere [24], and a factorial trial of cool roofs and heat literacy education is under way in Segamat [25]. Our findings suggest that women in Segamat would welcome such a measure. Tree cover along roads and around homes was valued for shade.

#### Energy

If air conditioning is the main protection that families rely on, then its cost and reliability are maternal and child health issues. In Malaysia, an electricity bill rebate of up to RM40 a month is targeted at households registered as hardcore poor [26]. Support for efficient appliances, solar power and electricity costs for households with pregnant women and infants deserves evaluation.

#### Work

Women raised the absence of leave before delivery. Heat protection for pregnant workers, including women who work outdoors and the self-employed, needs attention from employers and regulators.

### Strengths and limitations

The study’s strength is that the women set the terms. They chose the photographs, named the categories, ranked them and wrote the wish list, and we report these in their words. The household questionnaire allowed each account to be read against housing, cooling and income. The photographs give policy audiences something concrete.

The study has limitations that shape what can be claimed. It was small and from a single site: thirteen women took part in one workshop in one district. Only one participant was pregnant, so pregnancy is described mostly in recollection. Two participants were in their late fifties and were included as a protocol deviation, and one further woman did not report a pregnancy or postpartum status. All households had an air conditioner, 12 of 13 lived in brick houses and 12 had a car, although 11 of 13 reported incomes in the lower national bands. Women living in wooden or zinc-roofed houses without air conditioning, who may be more exposed, were largely absent, and the findings should not be read as their experience. Each woman had a short time to speak, in a group and with children present. This is usual in community workshops, but it means that sensitive topics such as money, household decision making and conflict were unlikely to surface. We did not conduct individual interviews, and we did not record dietary adaptation or hydration. The sticker exercise asked what helps most and did not rank what is hardest. Facilitators mentioned house materials and electricity costs when introducing the session, so these topics were partly prompted, and reflective roof paint may also have been introduced by a facilitator. Analysis used a bilingual transcript prepared by the team from the recording and notes, which condenses some exchanges. Quotations are the team’s English translation, checked against the Malay by a native speaker (HJ). Finally, photographs were taken during one week in late November, at the start of the north-east monsoon, which is not the hottest time of the year, and accounts may differ in the drier, hotter months.

### Unanswered questions and future research

The next step is to hear from women this study did not reach: those who are currently pregnant, those in informal or outdoor work, and those in poorly insulated homes without air conditioning. Individual interviews would allow questions about cost, control over cooling within the household and the hardest moments. Linking women’s accounts to measured indoor temperatures, and to birth outcomes in the surveillance cohort, would show whether the housing and cost factors that women identify correspond to measurable risk. The clinic, roof and energy measures on the wish list are candidates for co-designed structural intervention studies.

## Conclusion

For mothers in this Malaysian district, having an air conditioner did not solve the problem of heat. It changed the problem into one of bills, rooms, timetables and children, with antenatal care and paid work as further points of exposure. The women identified specific measures that would help: cooler roofs, affordable and reliable power, shaded and shorter clinic visits, and nurses who come to the home. Maternal health adaptation plans in humid tropical settings should start from lists like theirs.

## Supporting information

S1 Checklist. COREQ checklist

S2 File. Coding framework

## Data Availability

The minimal data set underlying the findings is within the manuscript and its Supporting Information files: participant characteristics (Table 1), the participants' categories and sticker ranking (Table 3), and the coding framework with all coded excerpts (S2 File). The audio recording, the full workshop transcript and the complete set of photographs cannot be shared publicly because they contain potentially identifying information about participants, and participants consented only to the specific uses of their photographs described in the consent form. Requests for access to these data can be sent to the Monash University Human Research Ethics Committee, quoting project 54592.

## Acknowledgments

We thank the women who shared their photographs and stories, and the SEACO field team.

An AI assistant (Claude, Anthropic) was used to produce a draft machine transcript of the recording, to tabulate the participant forms, to support the initial coding, and to draft and edit text. The authors reviewed the output against the source data and took full responsibility for the content.

## Supporting information

### S1 Checklist. COREQ checklist

**S2 File. Coding framework.** Codebook, coded excerpts and participants by theme matrix.

