## Supplementary material for "Understanding Women’s Experiences of Heat during Pregnancy and Early Motherhood: An Exploratory Photovoice Study in Segamat, Malaysia": S1 Checklist. COREQ checklist

**S1 Checklist. COREQ (consolidated criteria for reporting qualitative research), 32 items**

Reference: Tong A, Sainsbury P, Craig J. Int J Qual Health Care. 2007;19(6):349-357. Items in square brackets need a short addition to the manuscript or to this checklist before upload.

| **Item** | **Where reported** | **Notes** |
| --- | --- | --- |
| Domain 1: Research team and reflexivity |  |  |
| 1. Interviewer or facilitator | Methods, Discussion workshop | HJ (in Bahasa Melayu) with MR; other team members took notes |
| 2. Credentials | Title page; Methods, Research team and reflexivity | [Add degrees for each author] |
| 3. Occupation | Methods, Research team and reflexivity | Disciplines given for all four authors |
| 4. Gender | Methods, Research team and reflexivity | [Add] |
| 5. Experience and training | Methods, Research team and reflexivity | [Add one sentence on qualitative and photovoice experience] |
| 6. Relationship established before the study | Methods, Research team and reflexivity | One participant was known to two members of the team |
| 7. Participant knowledge of the facilitators | Methods, Photography phase | Orientation session covered the purpose of the study |
| 8. Facilitator characteristics | Methods, Research team and reflexivity | Lead investigator does not speak Malay and relied on bilingual colleagues |
| Domain 2: Study design |  |  |
| 9. Methodological orientation | Methods, Study design; Analysis | Photovoice; reflexive thematic analysis |
| 10. Sampling | Methods, Participants and recruitment | Open invitation (convenience sample) |
| 11. Method of approach | Methods, Participants and recruitment | Flyer shared by community WhatsApp group administrators, community pharmacy staff and SEACO personnel; online registration |
| 12. Sample size | Methods, Participants and recruitment; Results, Participants | 14 photographed, 13 attended the workshop |
| 13. Non-participation | Methods, Participants and recruitment | 17 identification numbers issued; 1 withdrew, 2 sent no photographs, 1 did not attend. Number who saw the flyer and did not respond is not known |
| 14. Setting of data collection | Methods, Discussion workshop | SEACO premises, Segamat |
| 15. Presence of non-participants | Methods, Discussion workshop | Children present; a team member supervised the play area |
| 16. Description of sample | Results, Participants; Table 1 |  |
| 17. Guide | Methods, Discussion workshop | Prompts adapted from SHOWeD |
| 18. Repeat sessions | Methods, Discussion workshop | One workshop; no repeat sessions |
| 19. Audio or visual recording | Methods, Data sources | Audio recording, 111 minutes |
| 20. Field notes | Methods, Data sources | Notes and three flipcharts |
| 21. Duration | Methods, Discussion workshop | Two hours |
| 22. Data saturation | Discussion, Strengths and limitations | Not sought; single exploratory workshop |
| 23. Transcripts returned to participants | Methods, Discussion workshop | Not returned; flipchart summary presented to the group for confirmation |
| Domain 3: Analysis and findings |  |  |
| 24. Number of data coders | Methods, Analysis | Two (MR and HJ) |
| 25. Description of the coding tree | Results, Table 2; S2 File | Six themes and 27 codes |
| 26. Derivation of themes | Methods, Analysis | Participants' own categories, then inductive themes |
| 27. Software | Methods, Analysis | Framework matrix in Microsoft Excel (S2 File); an AI assistant supported initial coding |
| 28. Participant checking | Methods, Discussion workshop; Public engagement | Summary confirmed in the workshop; findings to be shared at the February 2027 workshop and exhibition |
| 29. Quotations presented | Results, Themes from the women's stories | Quotations identified by participant identification number |
| 30. Data and findings consistent | Results | Themes linked to categories and requests in Tables 2 to 4 |
| 31. Clarity of major themes | Results; Table 2 | Six themes |
| 32. Clarity of minor themes | Results, Challenges and wishes; Discussion | Diverse cases described, including the one pregnant participant |
